# Undiagnosed Chronic Obstructive Pulmonary Disease and Multimorbidity in Low and Middle-Income Countries

**DOI:** 10.64898/2026.12.15.26370500

**Authors:** Oscar Flores-Flores, Trishul Siddharthan, Renata G Mendes, Saleh Al Sharmah, Patricia Alupo, Ram Chandyo, Gonzalo Gianella, Bruce Kirenga, J Jaime Miranda, Suzanne L Pollard, Shumonta A Quaderi, Nicole M Robertson, Arun K Sharma, Adaeze W Nzegwu, William Checkley, Julie A Barber, John R Hurst, the GECo Investigators

## Abstract

**Introduction:** Chronic obstructive pulmonary disease (COPD) often remains undiagnosed in the global south. Studies relying on self-reported COPD therefore likely underestimate the prevalence of multimorbidity and obscure the impact of COPD. We set out to estimate the prevalence and co-occurrence of other long-term conditions with COPD, quantify how incorporating spirometry-defined COPD alters multimorbidity prevalence, and examine associations between undiagnosed COPD and health-status.

**Methods:** We conducted a cross-sectional analysis of 10,709 adults aged ≥40 years from Nepal, Peru and Uganda. Long-term conditions were self-reported, with multimorbidity defined as ≥2 conditions. COPD was defined using quality-assured post-bronchodilator spirometry. Undiagnosed COPD was defined as spirometry-confirmed COPD without self-report. We report prevalence estimates and associations with health status examined using regression models.

**Results:** The prevalence of multimorbidity based on self-reported long-term conditions was 6.9%(95%CI6.4–7.3). Among participants with spirometry-defined COPD(n=995), 95% had no prior diagnosis and were classified as having undiagnosed COPD. Replacing self-reported COPD with spirometry-defined COPD increased the prevalence of multimorbidity to 8.4%(95%CI7.8–8.9).

Participants with undiagnosed COPD compared to those without COPD had lower EQ-5D scores overall, including among those with co-occurring arthritis, diabetes, and hypertension (p<0.05). Incorporating spirometry-defined COPD increased the prevalence of respiratory comorbidity across cardiometabolic conditions.

**Conclusions:** Undiagnosed COPD alters multimorbidity estimates and is embedded within cardiometabolic disease in global south populations. Reliance on self-reported COPD underestimates both the prevalence of multimorbidity and the impact of COPD on quality of life. Improved detection of COPD is important for accurately characterising and managing multimorbidity in resource-constrained settings.

## Introduction

Improved control of infectious diseases, population ageing and increasing exposure to modifiable risk factors including air pollution, unhealthy diets, physical inactivity and tobacco use are contributing to the growing burden of non-communicable diseases (NCDs) across the global south [1-3]. As the burden of NCDs increases, a growing proportion of individuals are living with multiple long-term conditions simultaneously [1]. The coexistence of two or more long-term conditions is defined as multimorbidity [4]. Multimorbidity is associated with higher mortality, increased care complexity and substantial economic costs to both individuals and health systems [4, 5].

Among conditions that contribute to multimorbidity, chronic respiratory diseases (CRDs) are often under-recognized. CRDs, including chronic obstructive pulmonary disease (COPD) accounted for 4.2 million deaths in 2023, and the burden is disproportionately concentrated in low- and middle-income country (LMIC) settings where limited access to early diagnosis, suboptimal treatment and prevalent environmental exposures contribute to high mortality [6].

COPD frequently co-occurs with other long-term conditions and is therefore a common component of multimorbidity [7]. For practical reasons, most studies of multi-morbidity rely on participant self-report, perhaps supplemented by medical records, but the likelihood of obtaining a diagnosis of individual long-term conditions varies by condition and setting. In particular, studies that rely on a self-reported diagnosis of COPD likely substantially underestimate the true prevalence and impact of COPD [8]. Underdiagnosis may therefore under-estimate and distort multimorbidity patterns and prevent a complete understanding of the contribution of COPD to overall health burden.

To address this, using a random population-based sample of over 10,000 adults from three global south settings, we aimed to: (1) estimate the prevalence of common long-term conditions and their co-occurrence; (2) quantify the impact of incorporating spirometry-defined COPD on multimorbidity prevalence estimates; and (3) examine the association between undiagnosed COPD and health status among individuals with other long-term conditions.

## Method

### Study design and Participants

This is a secondary analysis of the Global Excellence in COPD Outcomes (GECo)-1 study, the protocol [9] and main results [10] of which have been previously reported. In short, GECo1 was a cross-sectional study conducted between January 2018 and March 2020 to assess the discriminative accuracy of three case-finding instruments for COPD in three global south settings: Bhaktapur, Nepal; Lima, Peru; and Nakaseke, Uganda. A random age- and sex-stratified sample of 10,709 adults aged ≥40 years was recruited from community settings. Individuals were eligible to participate if they were able to perform undergo spirometry and had been residing full-time in prespecified catchment areas. Exclusion criteria were self-reported pregnancy, self-reported active pulmonary tuberculosis or receiving medication for pulmonary tuberculosis, or contraindications to spirometry.

### Definition and Selection of Variables

During study visits, participants were asked standardized questions about the presence of the most prevalent long-term conditions. We asked participants about arthritis; chronic respiratory disease (asthma, chronic bronchitis, emphysema, or COPD); diabetes; heart disease (of any type including but not limited to congenital, valvular, arrhythmia or ischaemic heart disease); hypertension; and severe mental illness (psychosis or schizophrenia). Each condition was recorded based on the participant’s response (“yes/no”) to the question: *“Has a health professional ever diagnosed you with this condition?”* Participants also reported the duration they had been diagnosed with each long-term condition, except for arthritis and severe mental illness. Multimorbidity was defined as the presence of two or more of these conditions [4]. Health-related quality of life was assessed using the EQ5D [11]. Depressive symptoms were assessed using the Patient Health Questionnarie-2 (PHQ-2), values ranging from 0-6 [12]. Post-bronchodilator quality-assured spirometry was used to confirm a diagnosis of COPD, defined as when the FEV1/VC ratio was below the lower limit of normal (LLN) using the Global Lung Function Initiative multi-ethnic population reference [13]. Spirometry was conducted by trained field technicians in accordance with the ATS/ERS technical standards and overread by study physicians for quality assurance [14]. Undiagnosed COPD was defined as COPD on spirometry with no self-reported COPD.

### Statistical Analysis

Estimates of prevalence, prevalence ratios and differences in means are reported with 95% confidence intervals. Prevalence ratios were obtained using binomial regression models. Differences in means for health scores were obtained using least squares regression. Since PHQ-2 has a limited scale, an additional analysis was carried out using ordinal logistic regression. We calculated a wealth index using an analysis that included access to safe water and sanitation, availability of electricity, asset ownership, household construction material and the number of children under age five years living in the house [15]. Analyses were conducted using STATA 19 and based on all available data.

### Ethics

All participants provided written informed consent in local language with trained research assistants. Ethical approval was obtained from University College London (UCL) Research Ethics Committee (9661/001), Johns Hopkins School of Medicine (IRB00139901), the Nepal Health Research Council (136/2017), AB PRISMA (Peru; reference CE2147.17) and the Uganda National Council for Science and Technology, Makerere University School of Medicine Research and Ethics Committee (SOMREC 2017–096). The parent study was registered at ClinicalTrials.gov (NCT03365713).

## Results

The socio-demographic characteristics of the participants, overall and by site, are reported in **Table 1**. Table 1 also reports the prevalence of individual self-reported long-term conditions, multimorbidity, COPD defined by self-report and by spirometry, as well as PHQ-2 and EQ-5D scores.

**Table 1.** Sociodemographic characteristics, LTCs and multimorbidity, health and quality-of-life measures, overall and by site:

|  | **Overall Cohort** | **Nepal** | **Peru** | **Uganda** |
|---|---|---|---|---|
| N | 10709 | 3534 | 3551 | 3624 |
| Age, mean (SD) years | 56.3 (11.7) | 56.2 (11.7) | 56.7 (11.3) | 56.2 (12.1) |
| Male, n (%) | 5325 (49.7) | 1765 (49.9) | 1783 (50.2) | 1777 (49.0) |
| Years of educational attainment, mean (SD) | 7.7 (3.8) | 7.9 (3.9) | 9.2 (3.8) | 6.1 (3.0) |
| Wealth index, score (SD) | 0.0 (16.9) | 1.0 (20.0) | 5.8 (11.5) | -6.6 (15.6) |
| BMI, mean (SD) kg/m<sup>2</sup> n= 10697 | 26.2 (5.3) | 26.0 (4.1) | 29.7 (4.7) | 23.1 (4.6) |
| Self-reported long-term conditions (LTC) |  |  |  |  |
| Hypertension, n (%) n= 10706 | 2074 (19.4) | 770 (21.8) | 729 (20.5) | 575 (15.9) |
| Diabetes, n (%) n= 10707 | 698 (6.5) | 305 (8.6) | 349 (9.8) | 44 (1.2) |
| Chronic Respiratory Disease, n (%) n= 10700 | 537 (5.0) | 164 (4.6) | 337 (9.5) | 36 (1.0) |
| Arthritis, n (%) n= 10707 | 353 (3.3) | 118 (3.3) | 203 (5.7) | 32 (0.9) |
| Heart disease, n (%) n= 10703 | 288 (2.7) | 91 (2.6) | 168 (4.7) | 29 (0.8) |
| Severe Mental Illness, n (%) n= 10706 | 64 (0.6) | 29 (0.8) | 19 (0.5) | 16 (0.4) |
| Self-reported multimorbidity, n (%), n=10702 | 738 (6.9) | 287 (8.1) | 386 (10.9) | 65 (1.8) |
| Number of self-reported LTCs n= 10,695 |  |  |  |  |
| 0 LTC | 7567 (70.8) | 2393 (67.7) | 2211 (62.5) | 2963 (81.8) |
| 1 LTC | 2390 (22.4) | 854 (24.2) | 942 (26.6) | 594 (16.4) |
| 2 LTCs | 620 (5.8) | 245 (6.9) | 317 (9.0) | 58 (1.6) |
| 3 or more LTCs | 118 (1.1) | 42 (1.2) | 69 (2.0) | 7 (0.2) |
| Self-reported COPD, n (%), n=10705 | 63 (0.6) | 55 (1.6) | 5 (0.1) | 3 (0.1) |
| COPD by spirometry, n (%), n= 10661 | 995 (9.3) | 634 (18.0) | 97 (2.7) | 264 (7.4) |
| PHQ-2, mean (SD) n= 10667 | 0.7 (1.1) | 0.5 (0.9) | 1.0 (1.3) | 0.5 (0.8) |
| EQ-5D, mean (SD) n= 10686 | 0.9 (0.2) | 0.8 (0.2) | 0.9 (0.2) | 0.9 (0.1) |

Values are mean (SD) or n (%) as appropriate. SD=Standard deviation
PHQ-2=Patient Health Questionnarie-2; EQ-5D= EuroQol 5-Dimensions questionnaire.
COPD defined by spirometry when the FEV<sub>1</sub>/FVC ratio was below the lower limit of normal (LLN) using the Global Lung Function Initiative multi-ethnic population reference [13].

The overall prevalence of multimorbidity based on self-reported long-term conditions was 6.9% (95% CI: 6.4–7.3). Peru had the highest prevalence (10.9%) and Uganda the lowest (1.8%). The most prevalent self-reported long-term condition across all sites was hypertension (19.4%) followed by diabetes (6.5%).

The prevalence of a COPD diagnosis by spirometry was 9.3%, with the highest prevalence in Nepal (18.0%), followed by Uganda (7.4%). 95% of participants with COPD were previously undiagnosed (described further below).

Figure 1. presents the prevalence of different pairs of self-reported long-term conditions. The most common pair was hypertension with diabetes, affecting 3.1% of the sample, followed by heart disease and hypertension (1.5%) and CRD with hypertension (1.4%).

**Figure 1.**
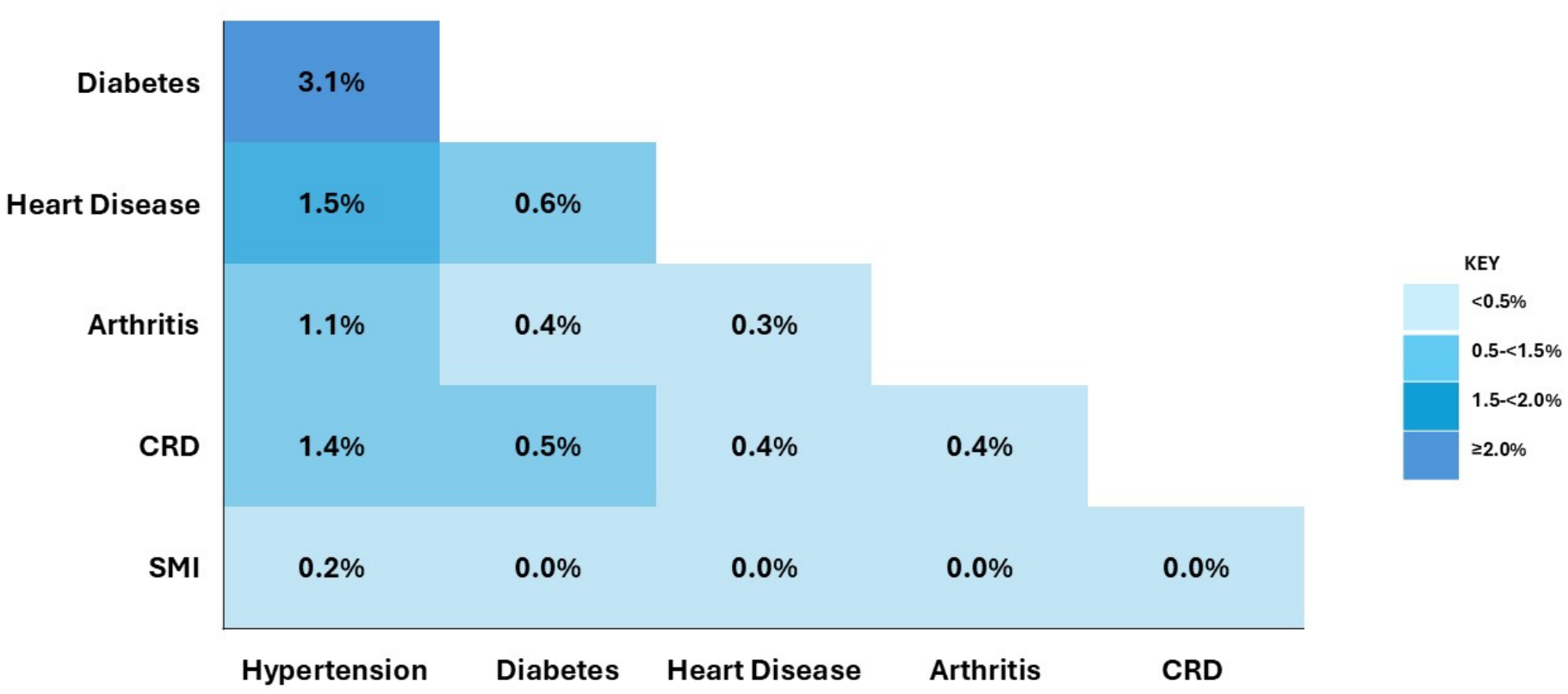
Pairwise Prevalence of co-occurring long-term conditions, based on participants’ self-report. CRD= Chronic Respiratory Disease, SMI= Severe Mental Illness.

**Table 2** reports the median time difference between diagnoses among participants with co-occurring long-term conditions. For pairs involving CRD, diagnoses of CRD tended to precede cardiometabolic conditions by 1–2 years.

**Table 2.** Sequence and timing of acquisition of co-occurring self-reported long-term conditions in participants with multi-morbidity.

| **Pair of LTCs (A & B)** | **Median difference (years)** | **Condition A first** | **Condition B first** | **Same year** |
|---|---|---|---|---|
| CRD & Diabetes (n=58) | 2 (IQR -1 to 18; 95% CI 0 to 6) | 56.9% | 25.9% | 17.2% |
| CRD & Heart disease (n=35) | 1 (IQR -2 to 20; 95% CI 0 to 7) | 51.4% | 28.6% | 20.0% |
| CRD & Hypertension (n=147) | 1 (IQR -4 to 15; 95% CI 0 to 5) | 51.7% | 35.4% | 12.9% |
| Diabetes & Heart disease (n=57) | 0 (IQR -4 to 3; 95% CI -0.4 to 1) | 38.6% | 36.8% | 24.6% |
| Diabetes & Hypertension (n=327) | 0 (IQR -3 to 2; 95% CI 0 to 0) | 32.4% | 37.3% | 30.3% |
| Heart disease & Hypertension (n=144) | 0 (IQR 0 to 4; 95% CI 0 to 0) | 39.6% | 44.4% | 16.0% |

CRD= Chronic Respiratory Disease. IQR= interquartile range. n does not always match those in table 2 as timing of diagnosis was missing for some participants. Differences were calculated as (years since diagnosis of condition A − years since diagnosis of condition B). Positive values indicate that condition A was diagnosed earlier. LTC= long-term condition.

### Impact of Undiagnosed COPD on Multi-Morbidity

COPD was identified by spirometry in 995 (9.3%) participants (**Table 1**). Among the 994 participants with available data for both spirometry and self-reported diagnoses, 95% (n=947/994) had no prior diagnosis of COPD and were therefore classified as having undiagnosed COPD.

Undiagnosed COPD had a significant impact on the measured prevalence of multimorbidity. When self-reported COPD was replaced with spirometry-defined COPD, the overall prevalence of multimorbidity increased from 6.9% to 8.4% (95% CI 7.8–8.9), with higher prevalence observed in Peru (10.9% to 11.3%), Nepal (8.1% to 11.0%) and Uganda (1.8% to 3.0%).

The prevalence of undiagnosed COPD in those with specific self-reported long-term conditions is reported in **Table 3**. Participants with hypertension (prevalence ratio, PR 1.11, 95% CI 0.95–1.28) and heart disease (PR 1.22, 95% CI 0.87–1.71) had a higher estimated prevalence of undiagnosed COPD compared with those without these conditions; however, these associations did not reach statistical significance.

**Table 3.** Prevalence ratios (PR) for undiagnosed COPD in people with specified self-reported long-term conditions (compared to those without that condition).

|  |  | **Undiagnosed COPD, n (%)** | **PR (yes vs no)<br>(95% CI)** |
|---|---|---|---|
| Arthritis | No (N=10305) | 924 (9.0%) |  |
|  | Yes (N=352) | 23 (6.5%) | 0.73 (0.49,1.09) |
| Diabetes | No (N=9961) | 890 (8.9%) |  |
|  | Yes (N=696) | 57 (8.2%) | 0.91 (0.71, 1.18) |
| Heart Disease | No (N=10366) | 916 (8.8%) |  |
|  | Yes (N=287) | 31 (10.8%) | 1.22 (0.87, 1.71) |
| Hypertension | No (N=8589) | 748 (8.7%) |  |
|  | Yes (N=2067) | 199 (9.6%) | 1.11 (0.95, 1.28) |
| Severe Mental Illness | No (N=10594) | 943 (8.9%) |  |
|  | Yes (N=63) | 4 (6.3%) | 0.71 (0.28, 1.84) |

CI = confidence interval

Regarding the impact on health status for those with undiagnosed COPD, **Table 4** compares mean PHQ-2 and EQ5D overall and in people with each long-term condition, who did and did not have undiagnosed COPD. We found that those with undiagnosed COPD had lower EQ5D both overall and within subgroups compared to those without undiagnosed COPD. In unadjusted analysis, statistically significant differences were observed overall and for subgroups with arthritis, diabetes and hypertension. The difference in PHQ-2 overall was significant in an analysis that adjusted for sex, age and site. Additional analyses of PHQ-2 using ordinal regression are reported in the online data supplement as Table E1, in. which there was significantly impaired PHQ-2 in those with diabetes and hypertension in the presence of undiagnosed COPD.

**Table 4.** Comparison of mean (SD) PHQ-2 and EQ5D score for people who do vs. do not have undiagnosed COPD in the co-occurring long-term conditions.

| **Patient Health Questionaire-2 (PHQ-2) score** |  |  |  |  |
|  | **No undiagnosed COPD<br>mean (SD)** | **Undiagnosed COPD<br>mean (SD)** | **Difference in means (95% CI)** | **Adjusted difference in means (95% CI)** |
|---|---|---|---|---|
| Overall | 0.66 (1.07)<br>n=9676 | 0.64 (0.97)<br>n=942 | -0.02 (-0.09, 0.05) | **0.09 (0.02, 0.16)** |
| Arthritis | 1.23 (1.43)<br>n=328 | 1.14 (1.25)<br>n=22 | -0.09 (-0.70, 0.52) | 0.07 (-0.53, 0.67) |
| Diabetes | 0.92 (1.28)<br>n=634 | 0.86 (1.11)<br>n=57 | -0.06 (-0.40, 0.28) | 0.22 (-0.12, 0.56) |
| Heart Disease | 1.21 (1.41)<br>n=225 | 1.19 (1.49)<br>n=31 | -0.01 (-0.54, 0.51) | 0.06 (-0.45, 0.58) |
| Hypertension | 0.91 (1.20)<br>n= 1864 | 0.78 (1.04)<br>n=191 | -0.13 (-0.30, 0.40) | 0.09 (-0.08, 0.27) |
| **EQ5D** |  |  |  |  |
|  | **No undiagnosed COPD<br>mean (SD)** | **Undiagnosed COPD mean (SD)** | **Difference in means (95% CI)** | **Adjusted difference in means (95% CI)** |
| Overall | 0.88 (0.16)<br>n=9696 | 0.78 (0.19)<br>n=947 | **-0.10 (-0.11, -0.09)** | **-0.05 (-0.06, -0.04)** |
| Arthritis | 0.76 (0.21)<br>n=329 | 0.64 (0.23)<br>n=23 | **-0.12 (-0.22, -0.03)** | -0.08 (-0.18, 0.007) |
| Diabetes | 0.82 (0.21)<br>n=639 | 0.75 (0.24)<br>n=57 | **-0.07 (-0.13, -0.01)** | -0.05 (-0.10, 0.01) |
| Heart Disease | 0.79 (0.23)<br>n=256 | 0.72 (0.23)<br>n=31 | -0.07 (-0.16, 0.01) | -0.04 (-0.12, 0.05) |
| Hypertension | 0.83 (0.19)<br>n=1867 | 0.74 (0.20)<br>n=199 | **-0.09 (-0.13, -0.07)** | **-0.05 (-0.08, -0.03)** |

SMI= Severe Mental Illness was excluded because numbers were too small (<5) in undiagnosed group. Difference in Means refers to Undiagnosed COPD minus No undiagnosed COPD. Adjusted analysis adjusts for sex, age and site.

Figure 2 presents the conditional prevalence of long-term conditions, showing the proportion of participants with condition Y among those with index condition X. Hypertension was the most common co-occurring condition across all index conditions, with particularly high prevalence among participants with heart disease (54.9%), diabetes (46.9%), arthritis (34.0%) and self-reported CRD (27.4%). When CRD was expanded to include spirometry-defined COPD (‘All CRD’), the prevalence of respiratory disease across all cardiometabolic conditions increased substantially, particularly among participants with heart disease (22.3% vs. 13.6%), hypertension (14.7% vs. 7.1%) and diabetes (14.1% vs.8.3%).

## Discussion

In a large, random population sample across three settings in the global south we report the prevalence and components of multimorbidity and, specifically, the impact of undiagnosed COPD in this context. The prevalence of multimorbidity using self-reported conditions alone was 6.9%, which increased to 8.4% when we included previously undiagnosed COPD. Undiagnosed COPD was associated with impairment in quality of life, overall and specifically in those with co-occurring arthritis, diabetes and hypertension. When chronic respiratory disease was expanded to include spirometry-defined COPD, the prevalence of respiratory comorbidity increased markedly across cardiometabolic conditions.

**Figure 2.**
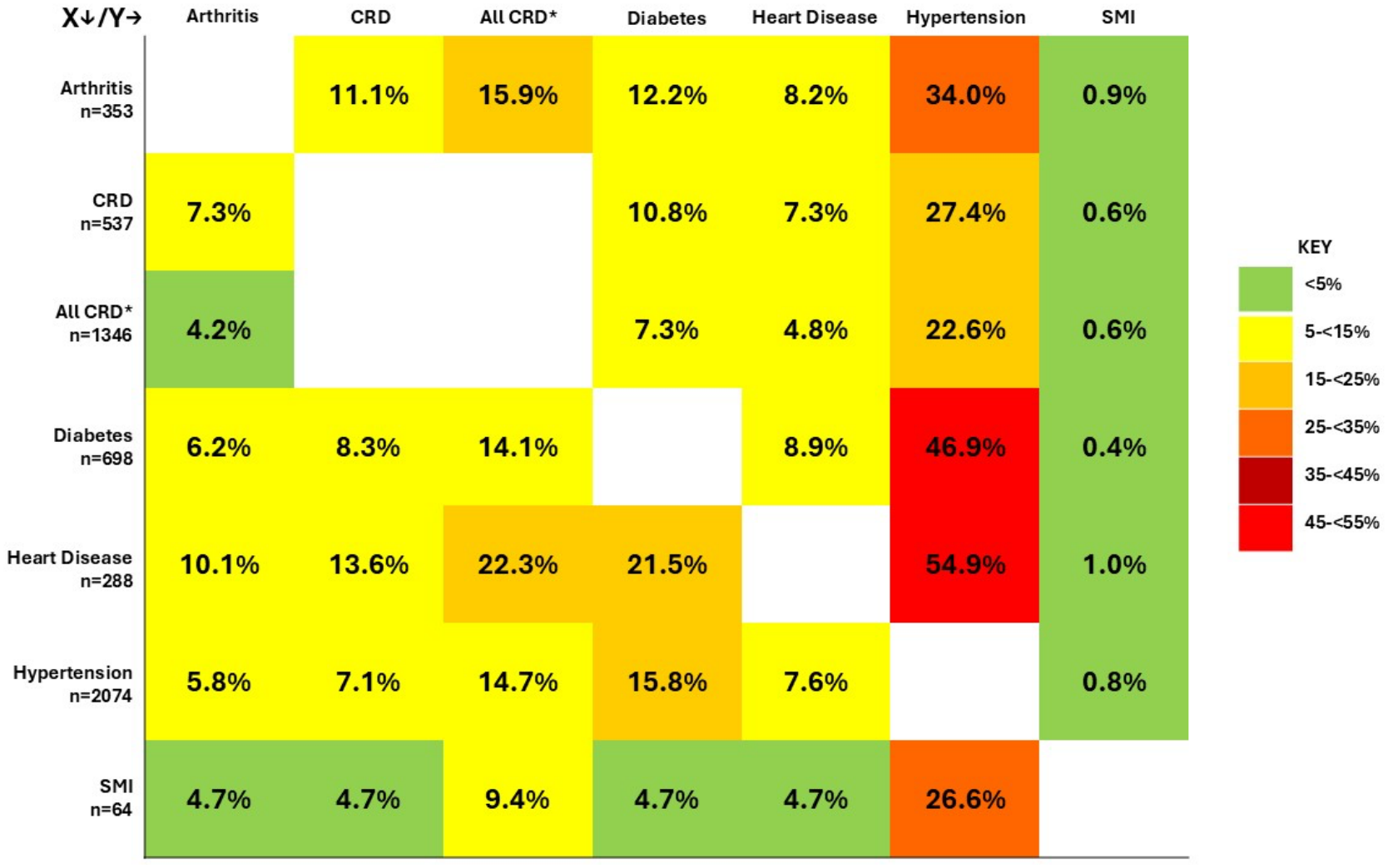
Conditional prevalence (%) of long-term conditions (Y) among participants with index condition X. Colour scale represents conditional prevalence (%); warmer shades indicate higher prevalence (see Key). Cells show the prevalence of condition Y among participants with condition X. CRD= Chronic Respiratory Disease. SMI= Severe Mental Illness. All CRD* includes undiagnosed COPD.

This study documents the impact of undiagnosed COPD on multimorbidity prevalence in global south settings. Given the high prevalence of undiagnosed COPD, prevalence estimates based on self-reported COPD significantly under-estimate the true prevalence of multimorbidity. Prior research has consistently shown that COPD is substantially underdiagnosed, particularly in LMICs, where limited access to spirometry, low awareness of respiratory symptoms and misattribution of breathlessness contribute to missed diagnoses [16]. Population-based studies such as the Burden of Obstructive Lung Disease (BOLD) initiative and PLATINO have demonstrated that a large proportion of individuals with spirometry-defined airflow limitation never receive a diagnosis of COPD [17, 18].

Estimates from the Global Burden of Disease Study further highlight discrepancies between modeled COPD prevalence and reported physician diagnoses, underscoring systematic under-recognition, particularly in the global south [18]. Importantly, COPD frequently co-occurs with cardiovascular disease, diabetes, depression, and other chronic conditions through shared risk factors and systemic inflammatory pathways [19-21]. Failure to identify COPD in epidemiologic surveys therefore not only obscures the true burden of respiratory disease but also introduces downward bias in estimates of multimorbidity, especially in settings where diagnostic capacity is limited and chronic disease burden is rising.

Our results have implications for health system responses. Given the availability of multiple interventions demonstrated to improve health-status in people living with COPD, and the impact of undiagnosed COPD on health-status, our data support case-finding for COPD, specifically in those with other long-term conditions. This is relevant in both clinical and public health contexts, to reduce the impact on health status we demonstrated to be associated with undiagnosed COPD. We have previously reported from this cohort that 49% of undiagnosed COPD is clinically significant based on symptom burden and/or exacerbation risk [10], with the biggest need in relation to provision of non-pharmacological interventions including education for respiratory health, vaccinations, pulmonary rehabilitation, smoking cessation and advice on biomass smoke exposure mitigation [22]. The current analysis suggests that case-finding might be most effectively delivered in settings for people with heart disease and hypertension [23].

Conversely, in people with self-reported CRD there was a high prevalence of other co-morbidity including more than 27% with hypertension. Where self-reported CRD and hypertension co-exist, our data suggest that CRD was more commonly diagnosed first, a median of two years earlier. This emphasises the importance of considering the presence of other long-term conditions in those living with CRD. Understanding the sequence of acquisition of individual long-term conditions making up multi-morbidity offers insights into how to best design and target holistic upstream preventative strategies to reduce the risk of developing multiple long-term conditions. These would most likely focus on minimising risk-factors and improving health literacy. Similarly, understanding different clusters of multi-morbidity in LMIC settings, and how these track with mortality [24] can inform the development of tailored interventions.

One concern regarding case-finding for CRD in those already diagnosed with an existing long-term condition is the concept of providing more care to those already in care, exaggerating rather than mitigating health inequalities. In addition, implementation of case-finding for COPD in LMIC settings and delivery of guideline based-care is associated with many challenges [25]. Nevertheless, leveraging opportunities to deliver case-finding in services for hypertension and diabetes, or HIV which are often more well-established should be explored further.

Population screening studies using objective testing for all prevalent long-term conditions have never been performed. There are therefore strengths to our analysis. We studied a random population sample at three diverse sites across three continents. We diagnosed COPD using gold-standard post-bronchodilator quality-assured spirometry. There are also limitations to our analysis. We only collected information on selected long-term conditions, not all diagnoses or factors such as disabilities which are included in some definitions of multimorbidity. Self-reported diagnoses may not be reliable and, as we demonstrate with COPD, can be associated with under-diagnosis in resource-constrained settings. This may be particularly true for severe mental illness which remains associated with significant stigma [26]. Self-report has risk of both under- and over-diagnosis, and this may vary by setting and disease, including associations with disadvantage and low health-literacy. Whilst we use COPD as an exemplar, active screening for other common long-term conditions may generate similar findings affecting prevalence estimates for multi-morbidity. We did not have length of time from diagnosis for all the conditions we asked about.

In conclusion, we report the impact of undiagnosed COPD on under-estimating the prevalence of multi-morbidity in three diverse global south settings and demonstrate the adverse impact of undiagnosed COPD on health status in those living with co-occurring long-term conditions. These data argue for better identification and management of chronic respiratory diseases generally, and specifically as a component of multimorbidity.

## Data Availability

All data produced in the present study are available upon reasonable request to the authors.

## Acknowledgements

This study was funded by the Medical Research Council (grant MR/P008984/1) under a Global Alliance for Chronic Diseases call. JRH is funded by the NIHR (project reference 303125) using UK international development funding from the UK Government to support global health research. The views expressed in this publication are those of the authors and not necessarily those of the NIHR or the UK government.

## Additional GECo Investigators not named as co-authors

Maria Cardenas, Santa Kumar Das, Natalie Rykiel, Laxman Shrestha

